# Who actually has cancer?: A machine learning phenotype for accurate identification of cancer cases in the EHR

**DOI:** 10.64898/2026.12.15.26370557

**Authors:** Sydney Lash, Chris D. Baggett, Isaiah Zipple, Katie Reeder-Hayes, William A Wood, Joshua T Fuchs, Peter Leese, Subhadeep Nag, Atinuke G. Oyinbo, Samyuktha Nandahakumar, Sofia Z. Dard, Cara Thurman Johnson, Claire Critchley, Jennifer Elston Lafata, Melissa A. Troester, Ashok Krishnamurthy, Caroline A. Thompson, Emily R. Pfaff

## Abstract

**Objective:** Computable phenotyping is widely used to identify patient cohorts in clinical data, but simple approaches (e.g., ICD-10 code matching) are unreliable for cancer, given its heterogeneity and a high frequency of spurious codes in patient records. Manually abstracted cancer registries offer accurate case ascertainment but suffer from reporting lag and incomplete EHR linkage, limiting their use for timely research. We developed and validated a cancer-type-agnostic machine learning phenotype that accurately identifies active cancer cases from EHR data alone, without registry data at the point of use.

**Materials and Methods:** Using linked data from the UNC Health EHR, a UNC hospital-based cancer registry, and the North Carolina Central Cancer Registry, we built a Positive Class of registry-confirmed cancer cases (12,537 episodes; 12,195 patients) across 11 cancer types and a Negative Class of patients with cancer ICD-10 codes but no registry entry (13,890 episodes; 9,992 patients). EHR-derived features capturing utilization, treatment, and EHR density metrics trained an XGBoost classifier on a 70/15/15 patient-level split, evaluated by AUROC, precision, recall, and F1 score.

**Results:** The model achieved an AUROC of 0.92, precision of 0.81, recall of 0.86, and F1 score of 0.83 on the held-out test set. Cancer-related healthcare utilization and EHR density index (drug and procedure residual) features contributed most to classification.

**Conclusion:** This EHR-only phenotype accurately identifies cancer cases without registry dependence and offers a scalable tool for trial recruitment, cohort identification, and cancer surveillance.

## Background and Significance

Computable phenotyping, or the use of code and algorithms to define patient cohorts in clinical data, is a commonplace informatics method deployed in numerous clinical research use cases. Computable phenotypes are used to identify potential participants for clinical trials, define cohorts for retrospective analyses, determine when clinical decision support tools should fire, and define populations for public health surveillance, among many other uses. Phenotypes range from very simple (“all patients with a diagnosis code of J45.X, asthma”) to highly complex (querying a multi-modal repository to find patients with a constellation of features from electronic health record (EHR), claims, imaging, and/or genomic data). Likewise, phenotypes fall on a spectrum from fully vetted through one or more validation studies, to relatively crude drafts used when testing hypotheses or determining study feasibility. Although the simple (and even the crude) approach can be sufficient for limited use cases, overreliance on the simple approach can compromise the quality and rigor of real-world-data-driven clinical research.

The simple approach is particularly problematic in the domain of cancer. For one, cancer is not a single disease: the criteria for defining breast cancer are entirely different than those defining leukemia. Moreover, ICD-10 diagnosis coding for cancer can be unreliable,[1–4] as patients may end up with multiple cancer diagnosis codes in their records as artifacts from cancer screenings that turn out to be benign, or codes that remain in the record long after cancer is in remission. However, cancer is a common exclusion criterion for clinical trials, in addition to being of interest for many analytical use cases (surveillance, environmental exposure modeling, outcomes research, etc.), which makes it desirable to be able to algorithmically determine whether a given patient has cancer of any type during a time period of interest. This speaks to the need for a cancer-type-agnostic computable phenotype that is more sophisticated than simple ICD-10 code matching.

Manually abstracted cancer registries are highly reliable sources of expert-curated cancer cases.[5] However, there is significant lag time between date of diagnosis and date of registration, and all hospitals and clinics across a health system may not share a common registry platform, limiting the practical utility of the hospital registry for many research use cases. Extracts from statewide cancer registries (e.g., the North Carolina Central Cancer Registry [NCCCR]) provide a more holistic view of the cancer cases across a state—however, state registries are not commonly directly linked with EHR data repositories and can be years out of date by the time its data are released for research use. As such, a computable phenotype that can accurately identify cancer cases from EHR data alone, without dependence on registry data, is needed to enable timely and rigorous research, clinical trial matching, and monitoring/surveillance efforts.

### Objective

As part of University of North Carolina at Chapel Hill’s ARPA-H-funded Cancer Identification and Precision Oncology Center (CIPOC), we have linked data across three sources: (1) the UNC Health EHR, (2) one of UNC’s hospital-based registries, and (3) the North Carolina Central Cancer Registry. In combination, these data sources enabled us to train a cancer identification machine learning model on EHR data validated against the registry gold standard. This trained model can then be applied to non-registry-linked EHR data to accurately identify active cancer cases in a time period of interest using *only* the EHR. We intend to deploy this highly performant model to suit a number of cancer cohort identification use cases, including as a much-needed alternative to the quick, but inaccurate, ICD-10-based approach.

## Materials and Methods

### Data Sources

This study was performed using linked data from UNC Health’s EHR, one of UNC Health’s hospital-based cancer registries, and an EHR–state registry crosswalk (the NCCCR, linked with the UNC Health EHR). This work was approved by the UNC Institutional Review Board, protocol #24-2790.

The EHR captures longitudinal clinical data for patients receiving care in any UNC Health facility. The hospital-based cancer registry contains confirmed cancer diagnoses from a subset of UNC Health cancer centers, manually abstracted by a UNC cancer registrar. The EHR-state registry crosswalk identifies patients who appear in the NCCCR and have received care within UNC Health for any reason, cancer-related or not. This crosswalk is created by UNC on a yearly basis using probabilistic linkage between the NCCCR and UNC Health’s enterprise EHR data warehouse. The relationship between these data sources is visualized in Figure 1, below.

**Figure 1.**
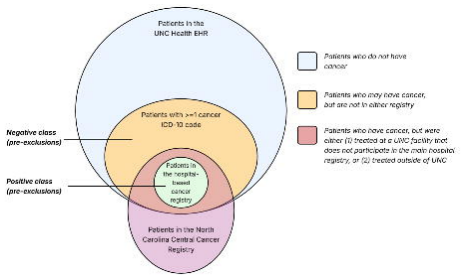
Visualizing the relationships between data sources used for this study. *Circles are not to scale*. Alt text: Nested Venn diagram of patient groups. The positive class comes from the hospital-based cancer registry, nested within the state cancer registry; the negative class is electronic health record patients with a cancer diagnosis code but no registry record.

### Cohort Creation

Our training, validation, and test sets were comprised of EHR data from patients in one of two cohorts: (1) patients with records in both the hospital-based and state registries (Positive Class) and (2) patients with one or more cancer ICD-10 codes in the EHR, but no accompanying registry entry (Negative Class). The Positive Class represents patients who had cancer and were treated at UNC Health in the study time period (10/1/2015 to 12/31/2022). The Negative Class, after making a series of exclusions as described below, represents patients who most likely did not have cancer in the study time period, yet do have >= 1 ICD-10 codes for cancer in their EHR. The Negative Class represents the group of patients that we would not want to qualify for a cancer computable phenotype, despite the presence of cancer code(s) in their records.

Critically, although patient presence in or absence from the registries was used as a cohort inclusion criterion for model training, no registry data was included in the feature tables used in this study. Rather, the feature tables use only EHR data, to simulate an environment in which accompanying registry data is not available.

#### Positive Class: Registry-Confirmed Cancer Cases

The source population for the Positive Class was defined as all patients >=18 years of age at time of diagnosis, present in the EHR–state registry crosswalk, with one or more of the following cancer types newly diagnosed between 10/1/2015 and 12/31/2022: female breast, lung, colon, rectum, prostate, endometrium, ovary, liver, bladder, leukemia, non-Hodgkin lymphoma, and multiple myeloma (*n =* 54,855). For each patient, we used EHR data to define cancer “episodes” using the earliest and latest recorded condition start dates for each cancer type, thus capturing the full EHR time period for each cancer instance.

We narrowed this group further to analytic cases—i.e., those patients whose cancer was diagnosed and/or treated at UNC Health (as opposed to patients with cancer diagnosed and/or treated elsewhere, who happen to be patients at UNC Health for other reasons). To do so, we joined the source population to the hospital-based cancer registry via a person-level cartesian join, linking each patient’s EHR cancer episodes to all corresponding registry records. We then filtered the cartesian product by only keeping matches where the EHR episode start date was within one year of the registry cancer start, the EHR cancer type matched the registry cancer type, and the “class of case” in the registry was *analytic*. Matching with the hospital-based registry resulted in a significant drop in the number of eligible patients, as the hospital-based registry is only used by a subset of the full UNC Health system. However, the tradeoff was the assurance that a given cancer case was treated at and registered by UNC Health, improving the reliability of our Positive label. The resulting set contained patients with one or more cancer episodes present in the EHR, the hospital-based registry, and the state registry diagnosed and/or treated at UNC Health. The final Positive Class dataset comprised 12,537 cancer episodes across 12,195 patients. A CONSORT diagram depicting the various exclusions described here is provided in Supplementary Methods.

#### Negative Class: ICD-10-CM Cancer-Coded Individuals Absent from the Registry

The Negative Class was constructed using EHR data exclusively and was comprised of patients >=18 years of age at time of diagnosis (1) with at least 1 ICD-10-CM code for one or more of the same cancer types listed in Positive Class between 10/1/2015 and 12/31/2022; (2) with no corresponding record in the hospital-based registry or EHR-state registry crosswalk; and (3) who received care at UNC Health sites that use the hospital-based registry (*n =* 55,651). Our rationale for this definition was as follows: any patient with a registerable cancer treated anywhere in North Carolina should be present in the state registry, which these patients are not; any patient receiving care at a site reportable to the hospital-based registry should be present in the hospital-based registry, which these patients are not—and yet, these patients all have at least one EHR diagnosis code for cancer. It is possible that some of these patients have recurrent cancer, which is not registered; we expand upon this limitation in the Discussion. In general, however, this cohort represents the patients that are most likely to be improperly identified as “has cancer” in purely EHR-defined cancer cohorts.

To ensure patients had meaningful clinical engagement at hospital-based registry-reportable facilities, we used patient encounter data to derive care site classifications. Each care site represented in the encounter data was categorized as either reportable or non-reportable depending on their parent location’s participation (or not) in the hospital-based registry. Patients were retained if they had at least one visit at a UNC Health facility during the six-month post-diagnosis window and if more than 25% of their cancer-coded encounters occurred at a reportable site. The final Negative Class dataset is comprised of 13,890 cancer episodes (in truth, cancer *code* episodes) across 9,992 patients.

### Feature engineering

All model features were constructed from EHR data points occurring within six months following the cancer diagnosis date, excluding (1) EHR Density Index features (see Table 1), which use data points within the calendar year of the cancer diagnosis date (though does not require a full year) and (2) “Years with UNC Health,” which considers the total amount of time during the study period a patient sought care with UNC Health. For both the Positive and Negative classes, the diagnosis date was defined as the EHR-derived cancer episode start date.

**Table 1.**
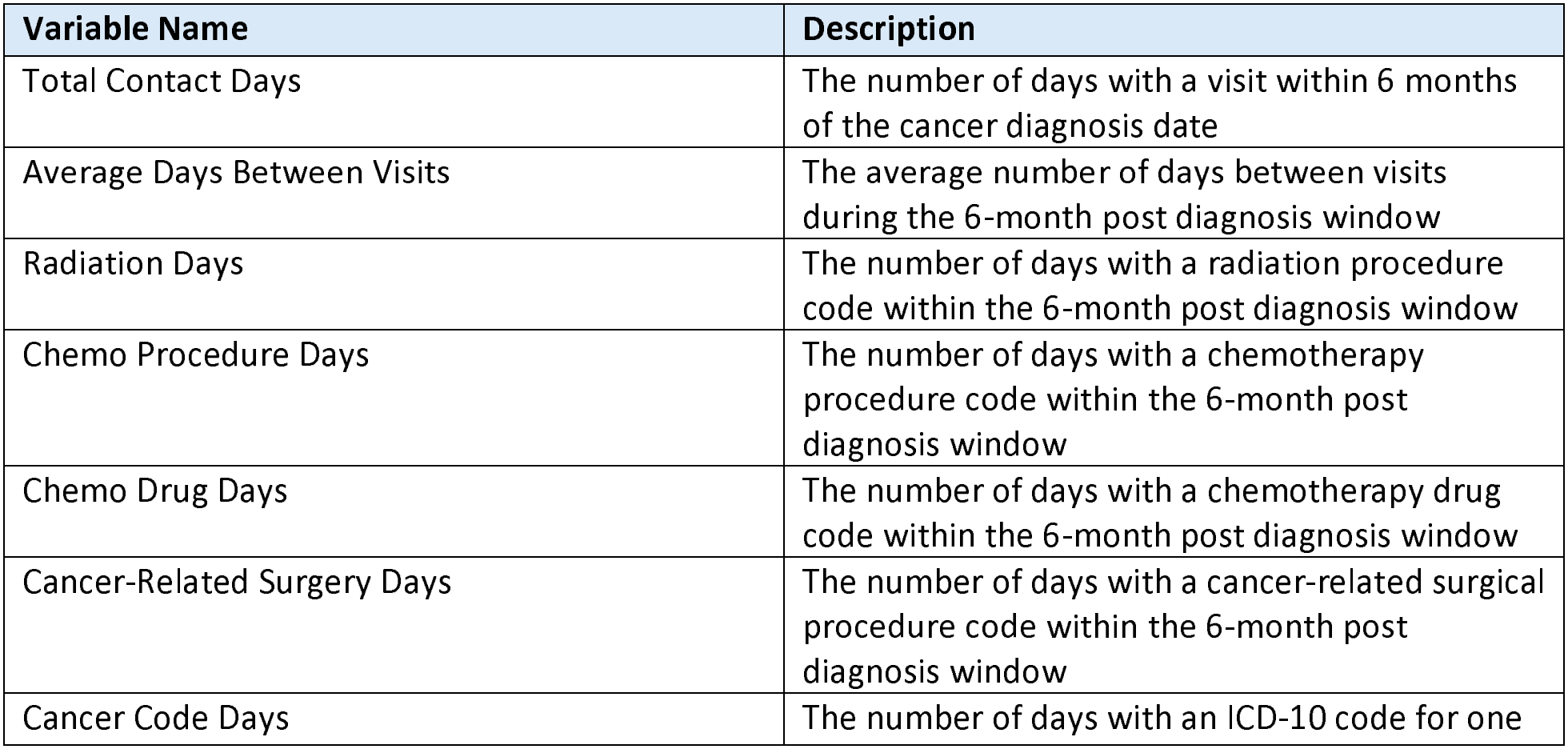
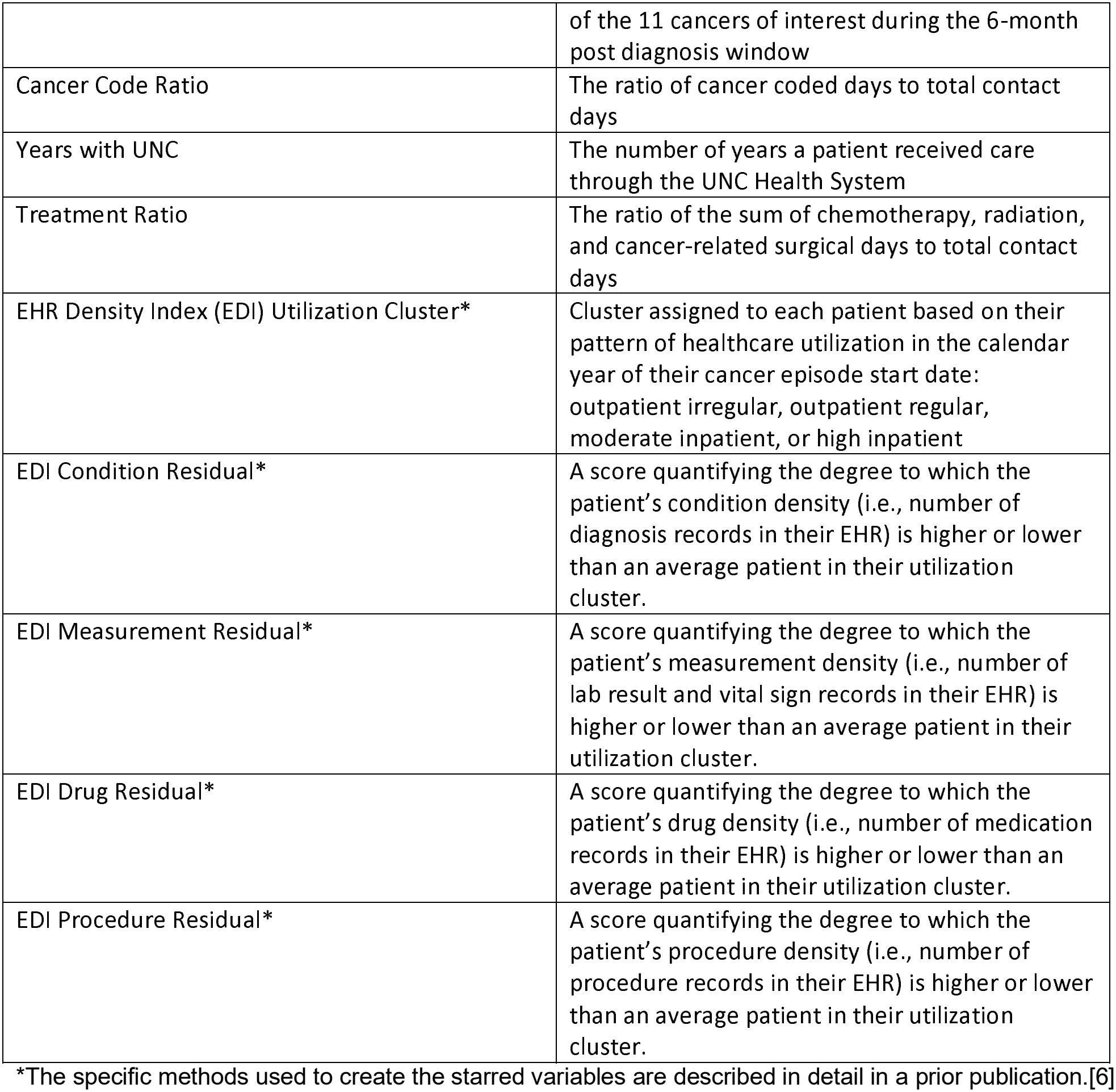
EHR-derived model features. All OMOP concept sets used to create these features are available in our code repository (see Data Sharing).

| **Variable Name** | **Description** |
|---|---|
| Total Contact Days | The number of days with a visit within 6 months of the cancer diagnosis date |
| Average Days Between Visits | The average number of days between visits during the 6-month post diagnosis window |
| Radiation Days | The number of days with a radiation procedure code within the 6-month post diagnosis window |
| Chemo Procedure Days | The number of days with a chemotherapy procedure code within the 6-month post diagnosis window |
| Chemo Drug Days | The number of days with a chemotherapy drug code within the 6-month post diagnosis window |
| Cancer-Related Surgery Days | The number of days with a cancer-related surgical procedure code within the 6-month post diagnosis window |
| Cancer Code Days | The number of days with an ICD-10 code for one of the 11 cancers of interest during the 6-month post diagnosis window |
| Cancer Code Ratio | The ratio of cancer coded days to total contact days |
| Years with UNC | The number of years a patient received care through the UNC Health System |
| Treatment Ratio | The ratio of the sum of chemotherapy, radiation, and cancer-related surgical days to total contact days |
| EHR Density Index (EDI) Utilization Cluster* | Cluster assigned to each patient based on their pattern of healthcare utilization in the calendar year of their cancer episode start date: outpatient irregular, outpatient regular, moderate inpatient, or high inpatient |
| EDI Condition Residual* | A score quantifying the degree to which the patient’s condition density (i.e., number of diagnosis records in their EHR) is higher or lower than an average patient in their utilization cluster. |
| EDI Measurement Residual* | A score quantifying the degree to which the patient’s measurement density (i.e., number of lab result and vital sign records in their EHR) is higher or lower than an average patient in their utilization cluster. |
| EDI Drug Residual* | A score quantifying the degree to which the patient’s drug density (i.e., number of medication records in their EHR) is higher or lower than an average patient in their utilization cluster. |
| EDI Procedure Residual* | A score quantifying the degree to which the patient’s procedure density (i.e., number of procedure records in their EHR) is higher or lower than an average patient in their utilization cluster. |

\*The specific methods used to create the starred variables are described in detail in a prior publication.[6]

Feature descriptions are shown in Table 1.

### Model development

The full dataset was partitioned at the patient level into training (70%), validation (15%), and test (15%) sets, yielding 18,529 training records across 15,530 patients (Positive Class: 8,769, Negative Class: 9,760), 3,976 validation records across 3,328 patients (Positive Class: 1,920, Negative Class: 2,056), and 3,922 test records across 3,329 patients (Positive Class: 1,848, Negative Class: 2,074). Splitting on unique patient identifiers, rather than episodes, prevented data leakage across splits. To account for the slight class imbalance, a class weight of 1.113 was applied to the positive class during training, derived from the ratio of negative to positive instances in the training set only. All modeling decisions were made using the training and validation sets, with the test set held out for final evaluation.

### Model evaluation

Two machine learning algorithms were trained and compared: a random forest and an XGBoost model. Both were trained to classify cancer episodes as “registerable cancer” (Positive Class) or “not cancer/not registerable cancer” (Negative Class). After comparing model performance and feature importances, we selected XGBoost for the final model.

Both models were evaluated on the held-out test set using area under the receiver operating characteristic curve (AUROC), precision, recall, and F1 score, reported by class and overall. Confusion matrices were generated to characterize classification performance, and feature importances were extracted to assess the relative contribution of each variable to classification decisions.

## Results

### Cohort Characteristics

Table 2 summarizes the demographics, cancer type, and feature values of the 26,427 episodes across 22,187 patients included in the study.

**Table 2.** Breakdown of patient demographics and cancer types across all included cancer episodes.

| **Variable** | **Positive Class** | **Negative Class** | **Total** |
|---|---|---|---|
| **N** | 12537 | 13890 | 26427 |
| **Age at Diagnosis** (mean, stdev) | 63.3 (12.4) | 61.5 (15.4) | 62.5 (13.9) |
| **Sex** |  |  |  |
| Female | 6959 (55.5%) | 6573 (47.3%) | 13532 (51.2%) |
| Male | 5576 (44.5%) | 7314 (52.7%) | 12890 (48.8%) |
| Unknown | <10 | <10 | <10 |
| **Race** |  |  |  |
| American Indian or Native Alaskan | 93 (0.7%) | 148 (1.1%) | 241 (0.9%) |
| Asian | 179 (1.4%) | 150 (1.1%) | 329 (1.2%) |
| Black | 2774 (22.1%) | 3124 (22.5%) | 5898 (22.3%) |
| White | 8860 (70.7%) | 9629 (69.3%) | 18489 (70%) |
| Other | 631 (5%) | 839 (6%) | 1470 (5.6%) |
| **Ethnicity** |  |  |  |
| Hispanic | 423 (3.4%) | 600 (4.3%) | 1023 (3.9%) |
| Other | 12114 (96.6%) | 13290 (95.7%) | 25404 (96.1%) |
| **Age Group at Diagnosis** |  |  |  |
| 18-24 | 35 (0.3%) | 275 (2%) | 310 (1.2%) |
| 25-34 | 228 (1.8%) | 821 (5.9%) | 1049 (4%) |
| 35-44 | 651 (5.2%) | 1144 (8.2%) | 1795 (6.8%) |
| 45-54 | 1811 (14.4%) | 1995 (14.4%) | 3806 (14.4%) |
| 55-64 | 3744 (39.9%) | 3422 (24.6%) | 7166 (27.1%) |
| 65-74 | 3816 (30.4%) | 3684 (26.5%) | 7500 (28.9%) |
| 75-84 | 1739 (14.3%) | 1971 (14.2%) | 3778 (14.3%) |
| 85+ | 444 (3.5%) | 572 (4.1%) | 1016 (3.8%) |
| **Cancer Type** |  |  |  |
| Breast | 2773 (22.1%) | 282 (2%) | 3055 (11.6%) |
| Colorectal | 1316 (10.5%) | 1798 (12.9%) | 3114 (11.8%) |
| Leukemia | 244 (1.9%) | 2116 (15.2%) | 2360 (8.9%) |
| Liver & Bile | 496 (4%) | 482 (3.5%) | 978 (3.7%) |
| Lung & Bronchus | 1841 (14.7%) | 2103 (15.1%) | 3944 (14.9%) |
| Female Genital | 1617 (12.9%) | 1261 (9.1%) | 2878 (10.9%) |
| Lymphoma | 863 (6.9%) | 3170 (22.8%) | 4033 (15.3%) |
| Male Genital | 2157 (17.2%) | 1234 (8.9%) | 3391 (12.8%) |
| Myeloma | 453 (3.6%) | 716 (5.2%) | 1169 (4.4%) |
| Urinary | 777 (6.2%) | 728 (5.2%) | 1505 (5.7%) |

### Model Performance

The XGBoost model was run on the test set (*n* = 3,922 records), achieving an AUROC of 0.92, precision of 0.81, recall of 0.86, and an F1 score of 0.83 (Figure 2). The distribution of model confidence scores across the test set is shown in Figure 3, demonstrating clear separation between the Positive and Negative classes, with Positive class scores clustering strongly near 1.0 and Negative class scores clustering near 0.0.

|  | Predicted Positive | Predicted Negative |
|---|---|---|
| Actual Positive | 1,580 (true positive) | 268 (false negative) |
| Actual Negative | 372 (false positive) | 1,743 (true negative) |

**Figure 2.**
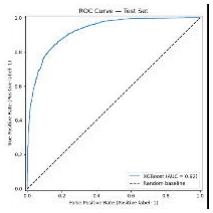
Receiver Operating Characteristic Curve and Confusion Matrix. All metrics are based on the held-out test set. Alt text: Receiver operating characteristic curve for the XGBoost model on the test set, rising steeply toward the upper left corner well above the random baseline, with an area under the curve of 0.92.

**Figure 3.**
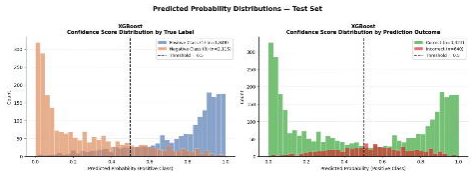
Predicted Probability Distributions. All metrics are based on the held-out test set. Alt text: Two histograms of predicted probabilities on the test set. Grouped by true label, negative cases cluster near 0 and positive cases near 1, overlapping around the 0.5 threshold. Grouped by outcome, the smaller set of incorrect predictions concentrates near the threshold.

Though the model is designed to be cancer type-agnostic, we quantified test set false negatives and false positives by cancer type to identify cancer types with significantly better- or worse-than-average performance.

### Feature Importance

Cancer-related healthcare utilization and EDI drug and procedure residuals demonstrated the highest Shapley importance values, while chemotherapy-related, general healthcare utilization, and EDI condition residual variables contributed least to model predictions. Shapley values for all features are provided in Supplemental Results, and are visualized in Figure 4, below.

**Figure 4.**
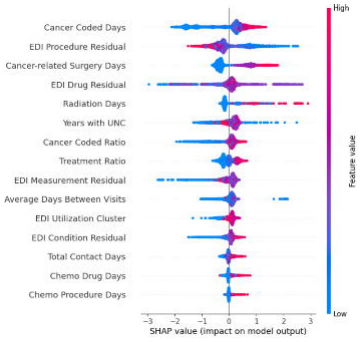
Directionality of each model feature. Dots to the right of the dividing line are from episodes classified as Positive; dots to the left are from episodes classified as Negative. Taken together, the color gradient of all the dots for each variable (the “beeswarm”) illustrates the relationship between the value of that variable and the classification—e.g., a low (blue) value for Cancer-Coded Days pushes a given record toward the negative class, while a high (red) value pushes towards the positive. Alt text: Shapley additive explanations beeswarm plot ranking 15 features by their influence on model predictions. Cancer-coded days, EDI procedure residual, and cancer-related surgery days rank highest; higher values of cancer treatment features generally push predictions toward the positive class.

Many model features (e.g., cancer-coded days, cancer-related surgery days, radiation days, cancer-coded ratio, treatment ratio, etc.) show a clear directional pattern in which higher feature values push predictions toward the Positive Class. Other variables, such as Years of Care at UNC, have non-linear relationships with classification that cannot be discerned from this diagram.

## Discussion

Using a large dataset of individuals with ICD-10 codes for cancer, we trained a highly specific and sensitive machine learning model (AUROC 0.92%) for identifying registry-confirmed cancer cases, irrespective of site of disease. Our phenotype is designed to identify registerable cases of cancer in the EHR without (1) depending solely on the presence of ICD-10 cancer codes, which are an unreliable signal, or (2) using data points from the cancer registry, which is often less readily accessible than the EHR and has a significant time lag that prevents rapid case ascertainment. There are multiple use cases for which this model can be deployed, including clinical trial recruitment, cohort creation for secondary research, and cancer surveillance.

Our XGBoost model demonstrated strong discrimination between the Positive and Negative classes, achieving an AUROC of 0.92. We reported our performance metrics using a threshold of 0.5; however, setting this threshold at higher or lower values would allow the model to serve the needs of a variety of downstream use cases that may emphasize higher precision or higher recall, respectively. For example, a surveillance use case might prioritize complete capture at the expense of additional false positives and may wish to set a lower threshold to raise recall. On the other hand, a trial recruitment use case may wish to set a higher threshold, raising precision, to ensure the charts they take time to review for eligibility are more likely to be good candidates.

Machine learning computable phenotypes must be clinically explainable to avoid high statistical performance that relies on non-generalizable patterns unlikely to hold outside the training population. In general, our top model features are directly related to cancer-related healthcare utilization (including days with cancer diagnosis codes, cancer-related surgeries, and radiation), reflecting clinical intuition of what distinguishes a patient undergoing active cancer treatment. This grounding in clinically meaningful features suggests the potential for generalizability beyond the UNC Health system. We were somewhat surprised by the relative unimportance of chemotherapy-related variables, despite the logical directionality of those variables. (Of note, Clarke & Feigelson (2016)[7] noticed similar behavior for chemotherapy variables in their cancer detection model.) this may be partly due to the fact that chemotherapy drugs are not necessarily specific to cancer, and thus do not significantly boost the model’s certainty. Additionally, there has been a recent move away from chemotherapy for treatment of some cancers—particularly breast cancer, which makes up a large proportion of the Positive Class. This speaks to the need to continually evaluate and update models over time as cancer treatment paradigms change.

As shown in Tables 3a and 3b, model performance differs by cancer type. Some amount of performance fluctuation may be unavoidable, based on prevalence of particular cancer types (and therefore available training data). Idiosyncratic coding patterns also contribute to the performance differences across types; e.g., breast cancer has high prevalence in the Positive Class and relatively low prevalence in the Negative Class, suggesting that the appearance of a breast cancer ICD-10 code in a record is more likely to reflect a true positive than, say, leukemia, which has a very high prevalence in the Negative Class compared to the Positive Class. Regardless, our results remain an improvement over the ICD-10 matching method, as that method would (incorrectly) label 100% of the patients in Table 3b as true positives.

**Table 3a.** False negatives in the test set by cancer type.

| **Cancer Type** | **Total True Positives in Test Set** | **Percent Incorrectly Classified by Model (False Negatives)** |
|---|---|---|
| Colorectal | 182 | 15.38% |
| Female Genital | 239 | 9.21% |
| Urinary | <120* | 6.96% |
| Leukemia | 36 | 27.78% |
| Myeloma | 62 | 25.81% |
| Liver & Bile | 80 | 41.25% |
| Male Genital | 346 | 11.56% |
| Lung & Bronchus | 302 | 20.53% |
| Lymphoma | 131 | 12.98% |
| Breast | 436 | 4.82% |

*\* Masked due to small cell count*

**Table 3b.** False positives in the test set by cancer type.

| **Cancer Type** | **Total True Negatives in Test Set** | **Percent Incorrectly Classified by Model (False Positives)** |
|---|---|---|
| Colorectal | 401 | 12.22% |
| Female Genital | 267 | 20.60% |
| Urinary | 193 | 34.20% |
| Leukemia | 595 | 6.39% |
| Myeloma | 154 | 11.04% |
| Liver & Bile | 149 | 22.15% |
| Male Genital | 254 | 20.47% |
| Lung & Bronchus | 527 | 28.08% |
| Lymphoma | 858 | 14.45% |
| Breast | 94 | 26.60% |

Strengths of this study include a large cohort spanning multiple years, as well as a unique Negative Class that represents patients who are most likely to be misclassified as having cancer, by virtue of stray ICD-10 codes, rather than patients with no cancer signal at all. As noted in Methods, it is possible that some patients in our Negative Class are patients with recurrent cancer that we were not able to identify as such. Recurrence is not registered, and though we believe our model has the potential to be very useful to accurately identify cancer recurrence, we currently lack a recurrence gold standard to validate against. In addition to not being registered, cancer recurrence is difficult to identify in the EHR, although cancer-type-specific EHR recurrence algorithms have been developed.[8,9] In future work, we will create an expert-curated recurrence gold standard, which will allow us to test whether our model can be repurposed to identify recurrence, as well as differentiate recurrence from incident cancer.

An additional limitation is our use of 11 cancer types, as opposed to all cancers—a necessity in order to align with the registry gold standard data available to us. We cannot be certain that the model will generalize to cancer types outside of these 11. Future work will enable us to broaden the set of cancers the model is trained on, and may result in different models tuned to different subsets of cancer (e.g., one model for solid tumors, and another for liquid cancers). In our next phase of work, we will turn to assessing accuracy across cancer types and evaluating the durability of our models to changing health care patterns and cancer treatment options.

## Conclusion

Here we have detailed the development and deployment of a machine learning cancer phenotype that identifies cancer cases directly from EHR data, without depending on cancer registry data at the point of use. Trained and validated against the cancer registry, the model leverages clinically relevant features to achieve strong discrimination between our Positive and Negative classes, with an AUROC of 0.92. Overall, our model advances the field by enabling efficient identification of cancer in EHR data beyond the method of simple (and inaccurate) ICD-10 code matching.

## Data Availability

All data produced in the present work are contained in the manuscript and/or available online at https://github.com/sydneyalash/CIPOC

## Data Sharing

The data used for this study is controlled by HIPAA and thus cannot be publicly shared. However, all model code, as well as the OMOP concept sets used to derive model features, are available at https://github.com/sydneyalash/CIPOC.

## Author Contributions

Study concept and design: SL, ERP; Acquisition of data: SL, CB, AGO, SN, SZD, CTJ, CC, CAT, ERP; Analysis and interpretation of data: SL, IZ, KRH, WAW, ERP; Drafting of the manuscript: SL, ERP; Critical revision of the manuscript: SL, CB, IZ, KRH, WAW, JTF, PL, SN, AGO, SN, SZD, CTJ, CC, JEL, MAT, AK, CAT, ERP; Administrative, technical, and material support: SZD, CTJ, CC; Study supervision: JEL, MAT, AK, CAT, ERP; Funding acquisition: JEL, MAT, AK, CAT, ERP

---

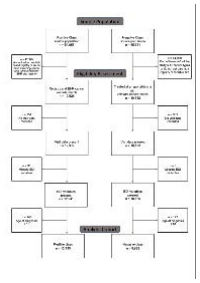

## References

1 Wong CR, Flores YN, Avila A, et al. Improving the accuracy and precision of disease identification when utilizing EHR data for research: the case for hepatocellular carcinoma. BMC Res Notes. 2025;18:410.

2 Abraha I, Montedori A, Serraino D, et al. Accuracy of administrative databases in detecting primary breast cancer diagnoses: a systematic review. BMJ Open. 2018;8:e019264.

3 Lyu HG, Stein LA, Saadat LV, et al. Assessment of the Accuracy of Disease Coding Among Patients Diagnosed With Sarcoma. JAMA Oncology. 2018;4. doi: 10.1001/jamaoncol.2018.2979

4 Luhn P, Kuk D, Carrigan G, et al. Validation of diagnosis codes to identify side of colon in an electronic health record registry. BMC Med Res Methodol. 2019;19:177.

5 Merriman KW, Broome RG, De Las Pozas G, et al. Evolution of the cancer registrar in the era of informatics. JCO Clin Cancer Inform. 2021;5:272–8.

6 Bhatia A, Lash S, McIntee T, et al. The EHR Density Index: A new method to control for EHR data inconsistency across patients. medRxiv. 2026.

7 Clarke CL, Feigelson HS. Developing an algorithm to identify history of cancer using electronic medical records. EGEMS (Wash, DC). 2016;4:1209.

8 Karimi YH, Blayney DW, Kurian AW, et al. Development and use of natural language processing for identification of distant cancer recurrence and sites of distant recurrence using unstructured electronic health record data. JCO Clin Cancer Inform. 2021;5:469–78.

9 Lee S, Kim JH, Ha HI, et al. Development of an automatic rule-based algorithm for the detection of ovarian cancer recurrence from electronic health records. JCO Clin Cancer Inform. 2024;8:e2300150.

