## Supplemental materials for "Who actually has cancer?: A machine learning phenotype for accurate identification of cancer cases in the EHR"

**Supplementary Material**

**Supplemental Methods**

***Figure S1. Consort diagram***

[INSERT FIGURE S1 HERE]

Alt text: Flowchart showing positive-class and negative-class patients passing through the same sequence of exclusions, from source population through eligibility assessment to the final analytic cohort, with patient counts removed at each step.

**Supplemental Results**

***Table S1. Shapley values for all model features***

| **Variable Name** | **Shapley Importance** |
| --- | --- |
| Cancer Coded Days | 0.64 |
| EDI Procedure Residual | 0.53 |
| Cancer-related Surgery Days | 0.53 |
| EDI Drug Residual | 0.34 |
| Radiation Days | 0.29 |
| Years with UNC | 0.26 |
| Cancer Coded Ratio | 0.25 |
| Treatment Ratio | 0.20 |
| EDI Measurement Residual | 0.19 |
| Average Days Between Visits | 0.15 |
| EDI Utilization Cluster | 0.15 |
| EDI Condition Residual | 0.13 |
| Total Contact Days | 0.08 |
| Chemo Drug Days | 0.07 |
| Chemo Procedure Days | 0.05 |
